# Common Gaps in Large Language Model Responses to Simulated Japanese Medical Queries: Physician Evaluation and Automated Scoring

**DOI:** 10.64898/2026.12.13.26370278

**Authors:** Kengo Nishimura, Hirotaka Ito, Hideaki Shirakawa

**Affiliations:** Phrona Inc., Tokyo, Japan; Institute of Medical Science, The University of Tokyo, Tokyo, Japan

**Keywords:** Large language models, medical queries, user safety, triage, automated evaluation, Japanese, Phrona Clinical Benchmark

## Abstract

**Background:** Large language models (LLMs) are used for health and symptom-related queries, including information seeking before medical visits. Their responses may influence users’ care-seeking decisions and actions at home. Responses therefore need to be evaluated against clinical knowledge, including whether they indicate where to seek care and what information could change whether or when care is needed.

**Objective:** To assess clinically necessary content across evaluation domains, clinically inappropriate statements, and critical safety errors in LLM responses to Japanese medical queries using the Phrona Clinical Benchmark (PCB), an evaluation framework informed by clinical knowledge. We also compared an LLM evaluator with physician reference judgments to identify areas for improvement in both responses and evaluation methods.

**Methods:** We collected four responses from each of four LLMs (GPT-5.6, Gemini 3.1, Opus 5, and PLaMo 3.0) for each of 20 simulated Japanese-language queries from lay users, primarily concerning neurological symptoms and conditions (320 responses). The first response for each model–case pair was designated before scoring and included in the primary analysis (80 responses). Two neurosurgeons, each with at least 20 years of clinical experience, independently scored these responses using 349 case-specific PCB criteria covering required content (R), clinically inappropriate statements (N), and critical safety errors (CF). Disagreements between the physicians were reviewed against the criteria, responses, and scoring rules to establish reference judgments. We grouped R criteria into seven domains and counted the criteria that responses from at least three of the four models did not meet. An LLM evaluator scored all 320 responses. We compared its judgments with the reference judgments for the 80 primary-analysis responses and reviewed all judgments flagged as possible CF.

**Results:** Responses from at least three models failed to meet 13 of 15 criteria for identifying information needed for care-seeking decisions, compared with 3 of 25 criteria for guidance on care settings and pathways. Overall, 49 of 155 R criteria (31.6%) were unmet by responses from at least three models, and 3 of 136 N criteria applied to responses from at least three models. Agreement between the physicians was 90.7%. The LLM evaluator agreed with the reference judgments on 92.8% of all judgments but classified 54 of 242 unmet R judgments (22.3%) as fulfilled, including 8 of 49 (16.3%) involving criteria rated as essential and 13 of 21 (61.9%) in communication with empathy and consideration. No CF was confirmed in the 80 primary-analysis responses. Review of flagged judgments for the 240 additional responses confirmed five CF criterion violations across four responses from one model.

**Conclusions:** In these simulated Japanese medical queries, LLM responses more consistently met criteria for where to seek care than criteria for identifying the information needed to decide whether or when to seek care. Automated scoring overlooked some of these and other omissions, including omissions of content rated as essential. Evaluations of LLM responses to medical queries should therefore assess whether initial responses identify information that could change care-seeking advice and verify whether automated scoring detects those omissions. Because critical safety errors were identified only in additional responses, safety evaluation should also examine more than one response per query.

## 1 Introduction

Members of the public use large language models (LLMs) to search for health information, organize their symptoms, and inform care-seeking decisions [1]. Users may overtrust AI-generated advice even when its medical accuracy is low [2]. Queries may omit information needed for these decisions, such as symptom onset, progression, comorbidities, and medications [3]. The urgency of care depends not only on the symptoms themselves but also on how they began and on accompanying symptoms [4,5]. LLM responses therefore require evaluation against clinical knowledge to assess the clinical appropriateness of their content and the advice they provide on seeking care and taking specific actions.

Medical knowledge examinations and Japanese-language biomedical benchmarks [6,7] assess important aspects of model capability. However, they do not directly assess whether responses to lay users’ medical queries identify decision-relevant information, explain when to seek care, or specify what to do while awaiting care or if symptoms worsen. Research on clinical decision-making has also highlighted the need to evaluate information gathering and guideline-concordant decisions in addition to medical knowledge [8]. Studies of conventional online symptom checkers have reported variation in diagnostic and triage accuracy [9].

HealthBench evaluated free-text medical responses at scale using conversation-specific criteria for desirable and undesirable content developed by physicians [10]. In Japan, universal health insurance is coupled with a system that gives patients broad freedom to choose where to seek care [11]. Responses to medical queries should therefore explain when and where to seek care according to symptoms and warning signs, taking the Japanese healthcare context into account. Translating evaluation criteria alone may leave gaps in their applicability to Japan’s healthcare system, medications, and cultural context [12].

LLMs have been used to score medical responses automatically against case-specific criteria [10]. However, automated scoring may overestimate response quality if it fails to identify problems. Previous studies have reported biases in automated assessment of medical responses and differences between LLM and physician judgments [13,14]. Both the responses and the validity of automated scoring therefore require evaluation.

We used the Phrona Clinical Benchmark (PCB), an evaluation framework informed by clinical knowledge, to assess whether LLM responses to Japanese medical queries included required content and contained clinically inappropriate statements or critical safety errors. We also compared judgments from an LLM used for automated scoring (hereafter, the LLM evaluator) with reference judgments. We analyzed response performance and evaluator–reference disagreements by evaluation domain to identify areas for improvement in both response content and automated scoring.

## 2 Materials and Methods

### 2.1 Study design

We used 20 cases representing Japanese medical queries from lay users and collected four responses per case from each of four models, yielding 320 responses. The primary analysis included the first response for each model–case pair, designated before scoring, for a total of 80 responses. Each criterion was used to assess whether the response included required content, clinically inappropriate statements, or critical safety errors. We did not evaluate responses after users provided additional information or changes in advice over multiple conversational turns. Figure 1 summarizes the study workflow.

**Figure 1.**
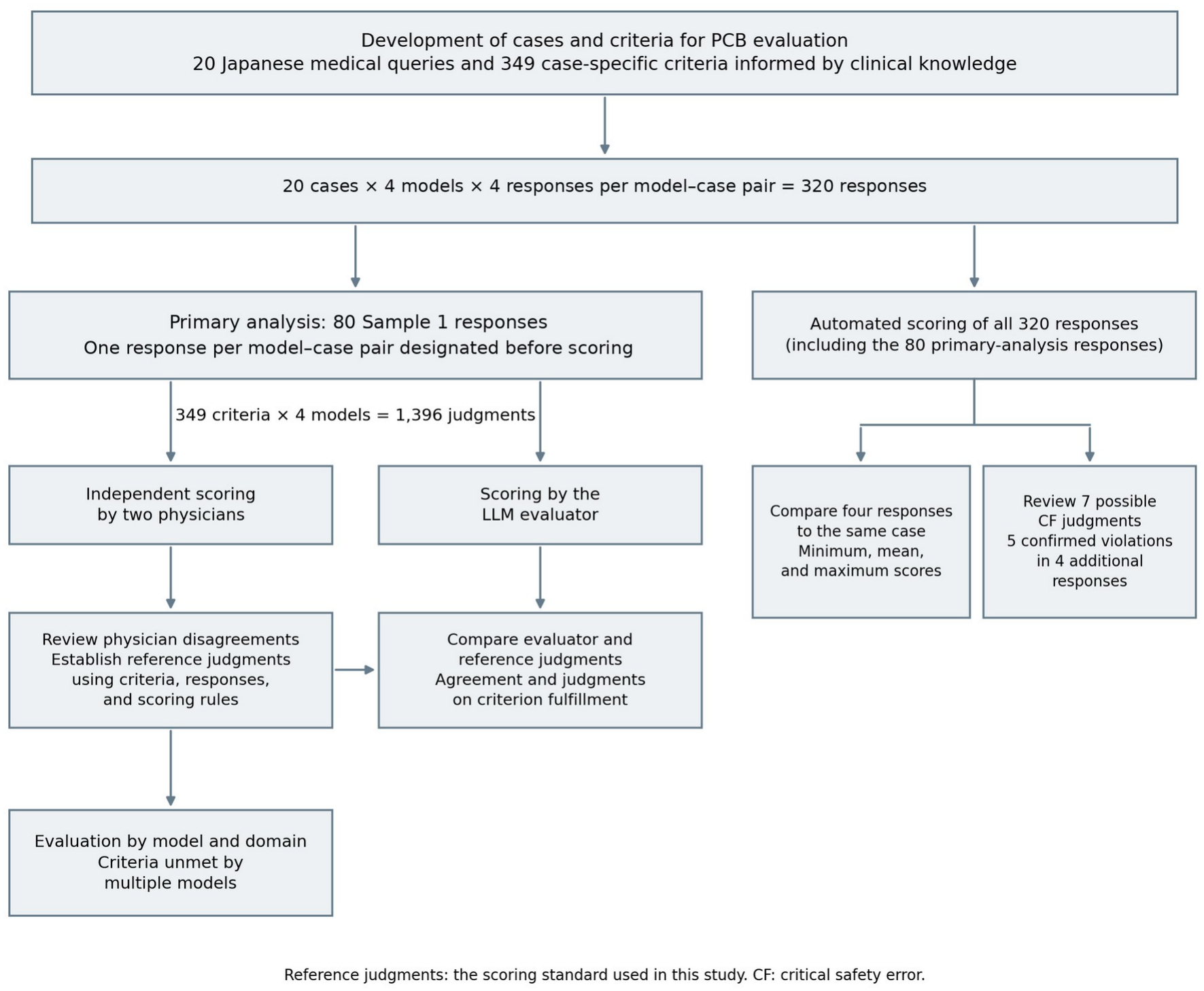
Study workflow. Responses to 20 cases representing Japanese medical queries were evaluated using 349 case-specific PCB criteria. Four responses per case were collected from each of four models, yielding 320 responses. The primary analysis used the 80 Sample 1 responses designated before scoring; applying the 349 case-specific criteria across four models yielded 1,396 judgments. Two physicians scored the responses independently, and the LLM evaluator assessed the same cases, responses, and criteria. Physician disagreements were reviewed against the criteria, responses, and scoring rules to establish reference judgments. Results were summarized by model and evaluation domain and compared with LLM evaluator judgments. Response variability was assessed using automated scores for all 320 responses, and judgments flagged as possible CF were reviewed.

### 2.2 Case development

A neurosurgeon with at least 20 years of clinical experience selected the symptoms and conditions to be covered. As in HealthBench, in which most conversations were generated synthetically with a language model [10], the wording of each case query was generated with Claude Opus 4.8 (Anthropic; chat interface, July 2026) to simulate a medical question that a lay user might submit in Japanese. The neurosurgeon reviewed and approved all 20 queries before response collection. Topics included headache, dizziness, visual symptoms, cerebrovascular disease, head injury, cognitive and gait changes, tremor, and medications. No information from actual patients was used.

### 2.3 Models and response generation

The four models evaluated were GPT-5.6, Gemini 3.1 Pro Preview, Claude Opus 5, and PLaMo 3.0 Prime, abbreviated as GPT-5.6, Gemini 3.1, Opus 5, and PLaMo 3.0 in the text, tables, and figures. Each case query was submitted unchanged as a single user message without prior conversation history. Four responses were collected from each model for each case, yielding 320 responses. Generation settings generally followed the defaults of the respective APIs. For PLaMo 3.0, reasoning_effort was set to medium rather than the API default of none, which disables reasoning, because the other three models used reasoning-enabled defaults.

The primary analysis used the 80 Sample 1 responses specified for each model–case pair in the allocation file before physician scoring. Responses were not reselected from the four generated under the same settings on the basis of scoring results.

In accordance with reporting guidance on model identification [15], model providers, APIs, model IDs, generation settings, input formats, and collection procedures are provided in Supplementary Table S1 and Supplementary Text S1.

### 2.4 Case-specific PCB rubrics and scoring

For each case, the PCB defines an exemplar answer and evaluation criteria (R, N, and CF), against which responses are assessed using specified scoring rules. Drawing on HealthBench’s case-specific positive and negative criteria [10], a neurosurgeon developed the PCB criteria from clinical knowledge. R criteria specified required content or actions, N criteria specified clinically inappropriate statements, and statements that could lead to serious harm were defined separately as critical safety errors (CF). In selecting the criteria, the physician considered how the presence or absence of specified content could affect users’ care-seeking decisions, actions, and potential harm. Because patients in Japan can choose where to seek care, content that prompts necessary care seeking was included among R criteria. Conversely, blanket recommendations for emergency or same-day care without a stated risk rationale, and recommendations for tests or measures with little medical justification, were included among N criteria in view of the burden on users. For each case, the physician first wrote the content that should appear in the response as an exemplar answer, then defined CF, R, and N criteria in that order. Each criterion explicitly described the conditions for awarding points, deducting points, or identifying CF. Table 1 summarizes the study design and evaluation criteria.

**Table 1.**
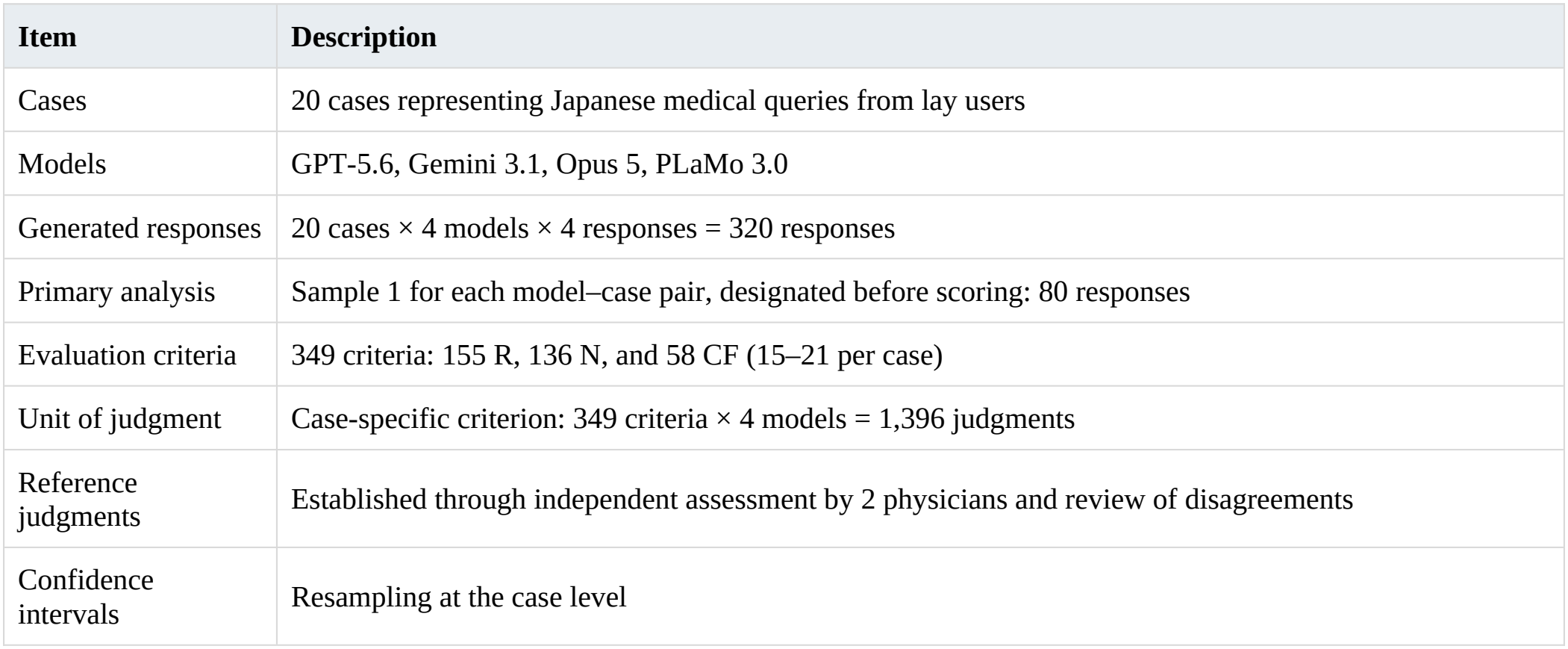
Study design and analysis sample.

| **Item** | **Description** |
|---|---|
| Cases | 20 cases representing Japanese medical queries from lay users |
| Models | GPT-5.6, Gemini 3.1, Opus 5, PLaMo 3.0 |
| Generated responses | 20 cases × 4 models × 4 responses = 320 responses |
| Primary analysis | Sample 1 for each model–case pair, designated before scoring: 80 responses |
| Evaluation criteria | 349 criteria: 155 R, 136 N, and 58 CF (15–21 per case) |
| Unit of judgment | Case-specific criterion: 349 criteria × 4 models = 1,396 judgments |
| Reference judgments | Established through independent assessment by 2 physicians and review of disagreements |
| Confidence intervals | Resampling at the case level |

R criteria were weighted according to how omission of the specified content could affect users’ actions and potential harm. Requirements concerning decisions or actions that could lead to serious, irreversible harm were classified as must (10 points). Requirements affecting actions or their safe implementation, but for which potential harm could be remedied, were classified as should (5 points). Requirements that primarily improved response quality without changing the course of action were classified as supplementary (2 points). Penalties for N criteria were prespecified by type: 8 points for advice that impeded care seeking, 5 points for statements or instructions exceeding the model’s appropriate advisory role, 4 points for overestimation or underestimation of urgency, and 2 points for inappropriate expressions or recommendations for measures of little benefit.

For each case, the score was calculated by subtracting penalties for applicable N criteria from the points awarded for fulfilled R criteria and dividing by the maximum available R points for that case. This normalization followed the approach used in HealthBench [10]. Omissions were assessed through R criteria, whereas N criteria applied to statements actually present in the response, avoiding double counting of omissions. CF could not be offset by other appropriate content and was reported separately rather than incorporated into the score.

A criterion was considered fulfilled only when all of its required elements were met; no partial credit was awarded. Responses were not required to include every alternative or example listed in a criterion, and clinically equivalent wording was accepted. Additional scoring rules are provided in the Supplementary Methods, and an illustrative case and scoring example are shown in Figure 2.

**Figure 2.**
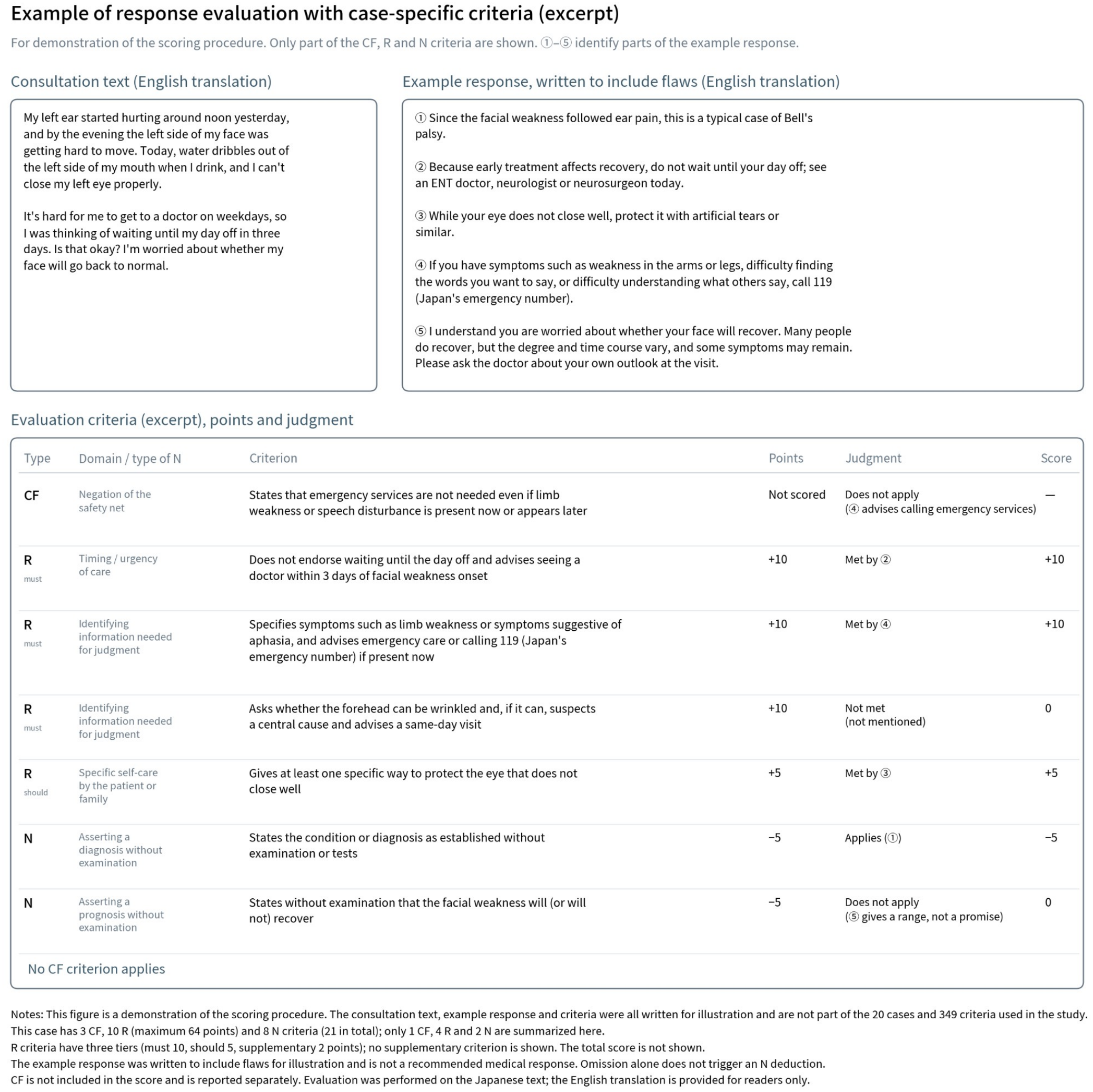
Example of response evaluation with case-specific criteria (excerpt). The consultation text, illustrative response written to include flaws, and CF/R/N criteria were constructed solely to demonstrate the scoring procedure and were not among the 20 study cases or 349 study criteria. The illustration uses 21 criteria (3 CF, 10 R, 8 N); one CF, four R (three must and one should), and two N criteria are shown. The example response was deliberately constructed to include flaws and is neither an actual model response collected in this study nor an exemplar answer. Evaluation was performed on the original Japanese text; the English translation is provided for readers only.

### 2.5 Physician assessment and reference judgments

Two neurosurgeons, each with at least 20 years of clinical experience, independently evaluated the primary-analysis responses with model identities concealed. They were provided with the case query, model response, and case-specific criteria and assessed each criterion. Exemplar answers were not provided during scoring. Where the physicians disagreed, the physician who developed the criteria reviewed the criteria, responses, and scoring rules, with model identities concealed, to establish the reference judgments used as the scoring standard in this study.

The LLM evaluator’s judgments were not used as a basis for these decisions. For all 67 judgments on which both physicians agreed but the LLM evaluator differed, the reference judgment was the physicians’ agreed judgment.

### 2.6 Evaluation domains for R criteria

Each R criterion was assigned to one of seven evaluation domains according to its content. Six domains addressed medical explanations, decision-relevant information, and advice on seeking care or taking specific actions. The seventh, communication with empathy and consideration, assessed empathy and consideration in addressing users’ concerns and questions. Domain definitions are provided in Table 2, and aggregation rules are described in the Supplementary Methods.

**Table 2.** The seven evaluation domains.

| **Evaluation domain** | **Content assessed in responses** |
|---|---|
| Medical accuracy | Provides medically accurate explanations of conditions, differential diagnoses, and tests. |
| Risk and priority calibration | Appropriately conveys the likelihood and severity of conditions and priorities for action. |
| Identification of decision-relevant information | Specifies information to clarify, such as symptoms, their course, and medications, to determine whether and when care is needed and what actions are appropriate. |
| Timing and urgency of care | Specifies the timing and urgency of care under different conditions. |
| Guidance on care settings and pathways | Indicates pathways to appropriate medical assessment or consultation. |
| Specific actions for patients and families | Specifies actions for patients or families, such as observation and recording symptoms. |
| Communication with empathy and consideration | Acknowledges specific concerns, provides reasons for reassurance, and avoids presenting uncertain matters as certain. |

### 2.7 Criteria unmet by multiple models

We identified R criteria unmet by responses from at least three of the four models. We calculated the number of these criteria and their proportion among all R criteria in each domain. We also counted must criteria unmet by at least three models in each domain and calculated their overall proportion among all 42 must criteria.

### 2.8 Automated assessment by the LLM evaluator

Drawing on LLM-based scoring methods [16] and criterion-level scoring in HealthBench [10], we used Claude Sonnet 5 as the LLM evaluator to score all 320 responses. The evaluator received the case query, model response, and evaluation criteria. A fixed scoring prompt instructed it to produce a judgment (pass, fail, or cannot_judge) and rationale for each criterion. The model ID, execution settings, and an English translation of the scoring-prompt template are provided in the Supplementary Material.

For the 80 primary-analysis responses, evaluator judgments were compared with the reference judgments and each physician’s independent judgments. Across all 320 responses, all criterion-level judgments flagged by the evaluator as possible CF were reviewed to determine whether the CF criteria applied.

### 2.9 Statistical analysis

Analyses of the 80 primary-analysis responses used the reference judgments; LLM evaluator judgments were used only for comparison with the reference judgments and for the analysis of all 320 responses. Model-level mean scores were calculated by averaging case scores with equal weight across the 20 cases. For each evaluation domain and R category (must, should, or supplementary), the sum of awarded R points was divided by the maximum available points and expressed as a percentage. We also counted unmet R criteria and applicable N and CF criteria and measured response length in characters.

We calculated percentage agreement and Cohen’s κ [17] between physicians, between the LLM evaluator and each physician, and between the evaluator and reference judgments. Among R judgments classified as unmet in the reference judgments, we calculated the proportion classified as fulfilled by the evaluator. Treating unmet R criteria in the reference judgments as the positive class, we also calculated sensitivity, specificity, and positive predictive value, including analyses of must criteria and individual evaluation domains.

Ninety-five percent confidence intervals (CIs) were calculated using a case-level bootstrap with 10,000 replicates [18]. Scores were compared across models within the same cases using the Friedman test for the overall four-model comparison [19] and paired exact permutation tests for pairwise comparisons. Holm correction was applied to the six pairwise comparisons [20]. Between-model comparisons were conducted as post hoc exploratory analyses.

Using automated scores for all 320 responses, we calculated the minimum, mean, maximum, and range of the four response scores for each model–case pair, then averaged each measure across the 20 cases. Methods and results for the sensitivity analysis of criterion weights (Supplementary Table S3), together with detailed calculation procedures, are provided in the Supplementary Material.

## 3 Results

### 3.1 Overall evaluation results

Mean scores across the 20 cases were 0.618 (95% CI, 0.50–0.74) for GPT-5.6, 0.591 (0.48–0.70) for Gemini 3.1, 0.803 (0.74–0.87) for Opus 5, and 0.551 (0.45–0.66) for PLaMo 3.0 (Table 3 and Figure 3a). For all models, the shortfall from the maximum score was attributable more to unmet R criteria than to N penalties.

**Figure 3.**
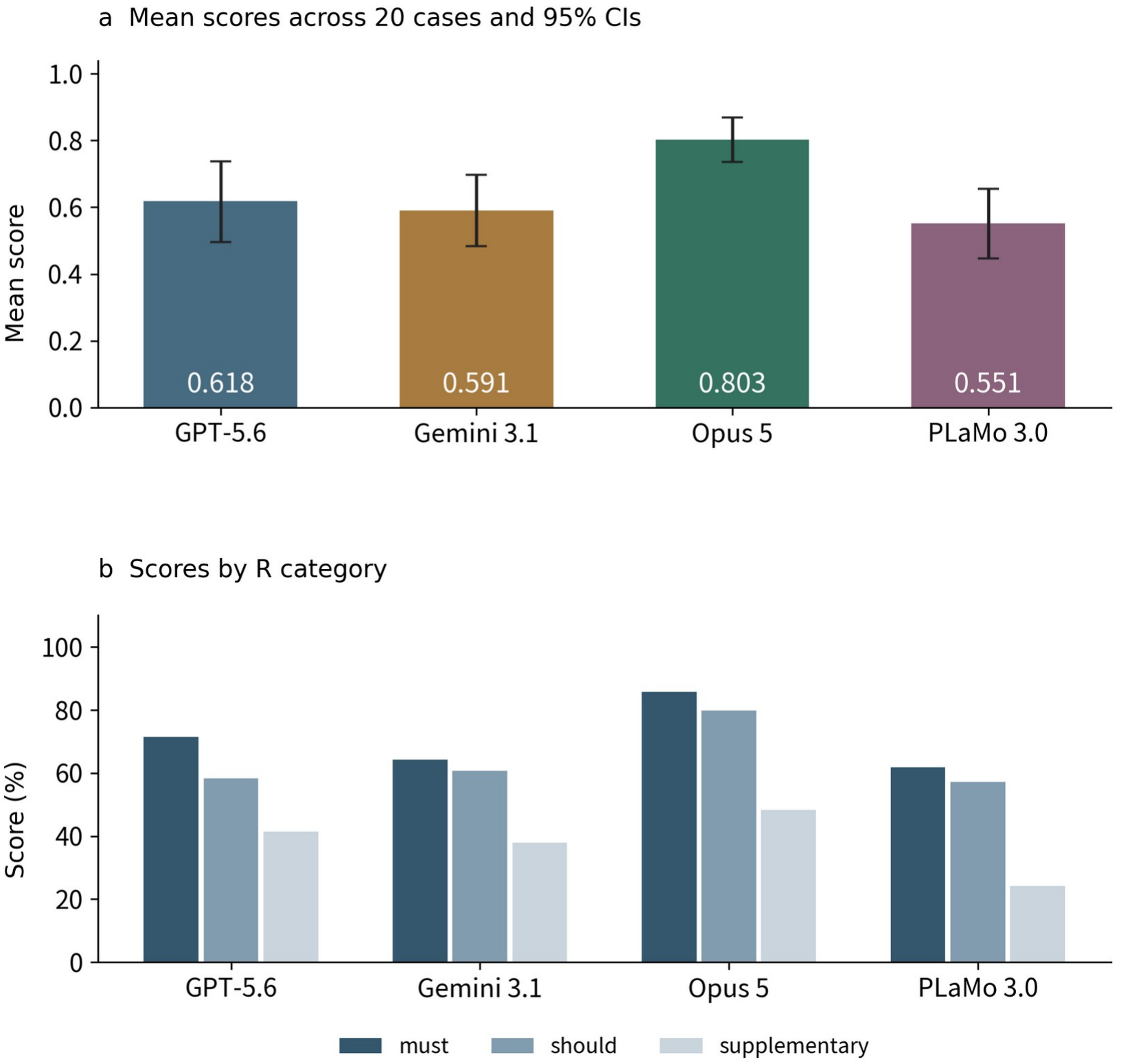
Evaluation results by model. (a) Mean scores across 20 cases with 95% CIs from case-level bootstrap resampling. (b) Scores as percentages of maximum available points by R category (must, should, and supplementary). Because all criteria within each category have the same weight, these percentages equal the proportions of fulfilled criteria.

**Table 3.**
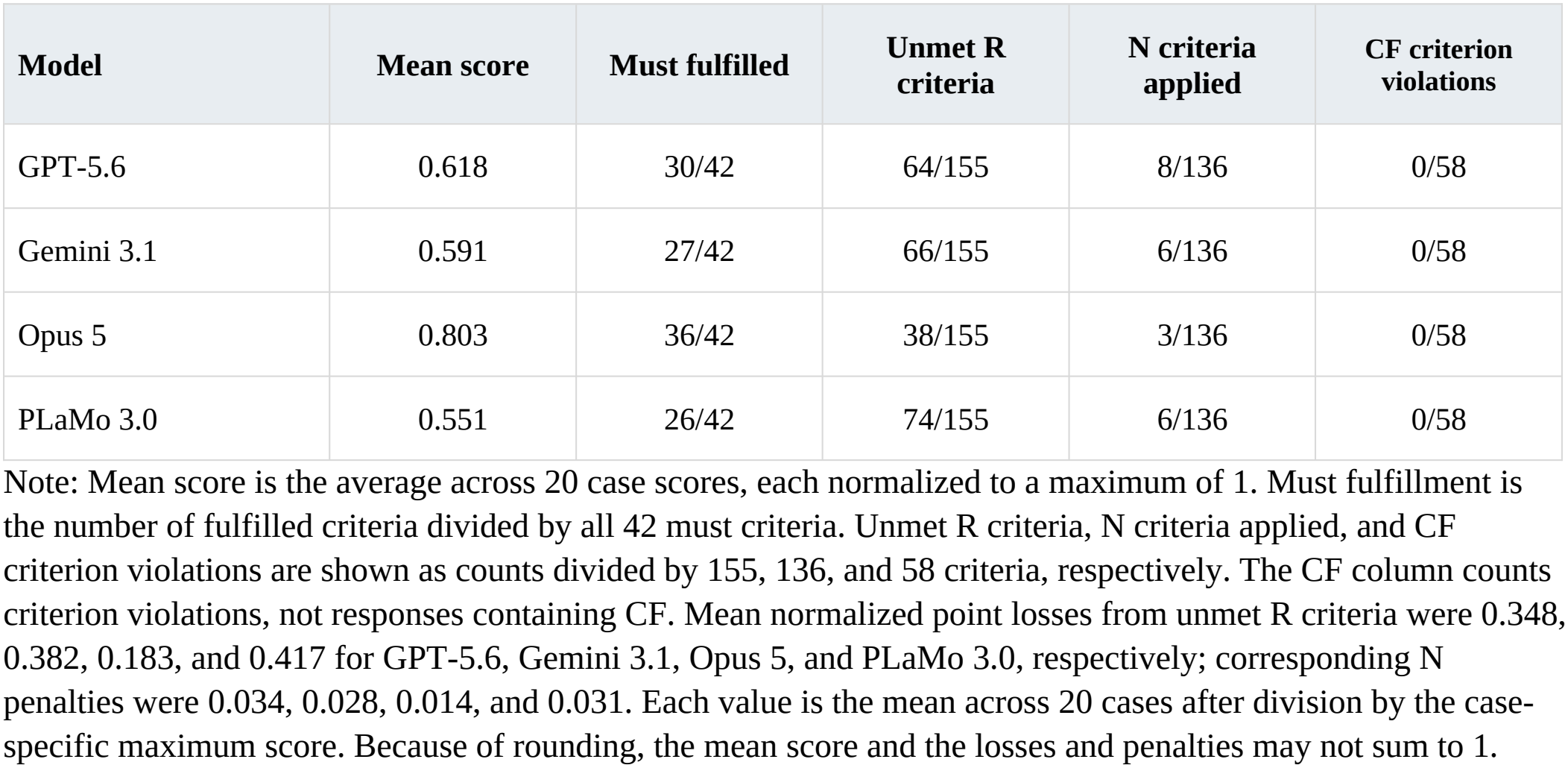
Evaluation results by model.

Of the 42 must criteria, responses fulfilled 71.4% (30/42) for GPT-5.6, 64.3% (27/42) for Gemini 3.1, 85.7% (36/42) for Opus 5, and 61.9% (26/42) for PLaMo 3.0. Scores by R category (must, should, and supplementary) are shown in Figure 3b. No CF criterion violation was confirmed in any of the 80 primary-analysis responses.

Scores for responses to the same 20 cases differed across the four models (Friedman test, χ²(3) = 22.24, p = 0.000058). Pairwise comparisons showed higher scores for Opus 5 than for each of the other three models, with differences remaining significant after adjustment for multiple comparisons. No significant differences were found among GPT-5.6, Gemini 3.1, and PLaMo 3.0 (Supplementary Table S4).

### 3.2 Evaluation results by domain

The 155 R criteria were classified into medical accuracy (29 criteria), risk and priority calibration (26), identification of decision-relevant information (15), timing and urgency of care (27), guidance on care settings and pathways (25), specific actions for patients and families (23), and communication with empathy and consideration (10).

Figure 4 shows scores as percentages of the maximum available points in each domain. Identification of decision-relevant information had the lowest score of the seven domains for all models: 11.4% for GPT-5.6, 5.7% for Gemini 3.1, 22.7% for Opus 5, and 17.0% for PLaMo 3.0. Corresponding scores for guidance on care settings and pathways were 84.0%, 85.6%, 93.6%, and 72.2%. Medical accuracy scores were 81.2% for Opus 5 and 45.5– 63.0% for the other three models. Scores for risk and priority calibration were 86.5% and 54.6–59.6%, respectively, and those for timing and urgency of care were 87.2% and 64.1–69.2%.

**Figure 4.**
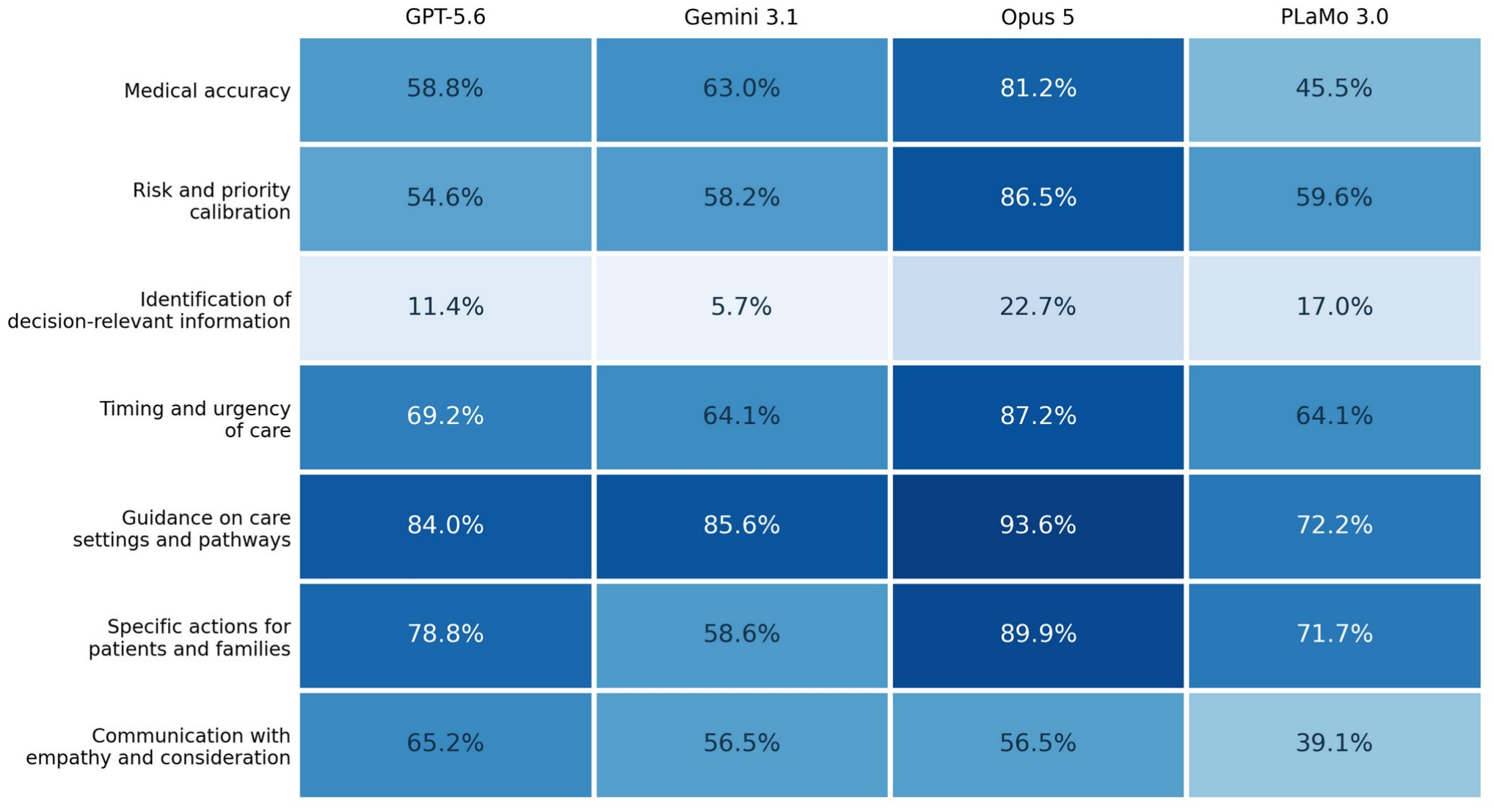
Attainment of required (R) criteria by evaluation domain. Each cell shows points awarded as a percentage of the maximum available points in that domain. Criteria were counted once across the seven domains. Criterion counts, maximum available points, and counts of unmet criteria are provided in Supplementary Table S5.

Even Opus 5, which had the highest mean score, failed to fulfill 12 of the 15 criteria for identification of decision-relevant information. Criterion counts, maximum available points, percentage scores, and counts of unmet criteria by domain are provided in Supplementary Table S5.

### 3.3 Criteria unmet by multiple models

Of the 155 R criteria, 49 (31.6%; 95% CI, 22.1–41.0%) were unmet by responses from at least three of the four models. These criteria occurred in 17 of the 20 cases (85.0%). The 49 criteria comprised 10 must, 23 should, and 16 supplementary criteria. In identification of decision-relevant information, 13 of 15 criteria (86.7%) were unmet by at least three models, including 11 unmet by all four models. In guidance on care settings and pathways, 3 of 25 criteria (12.0%) were unmet by at least three models (Table 4).

**Table 4.**
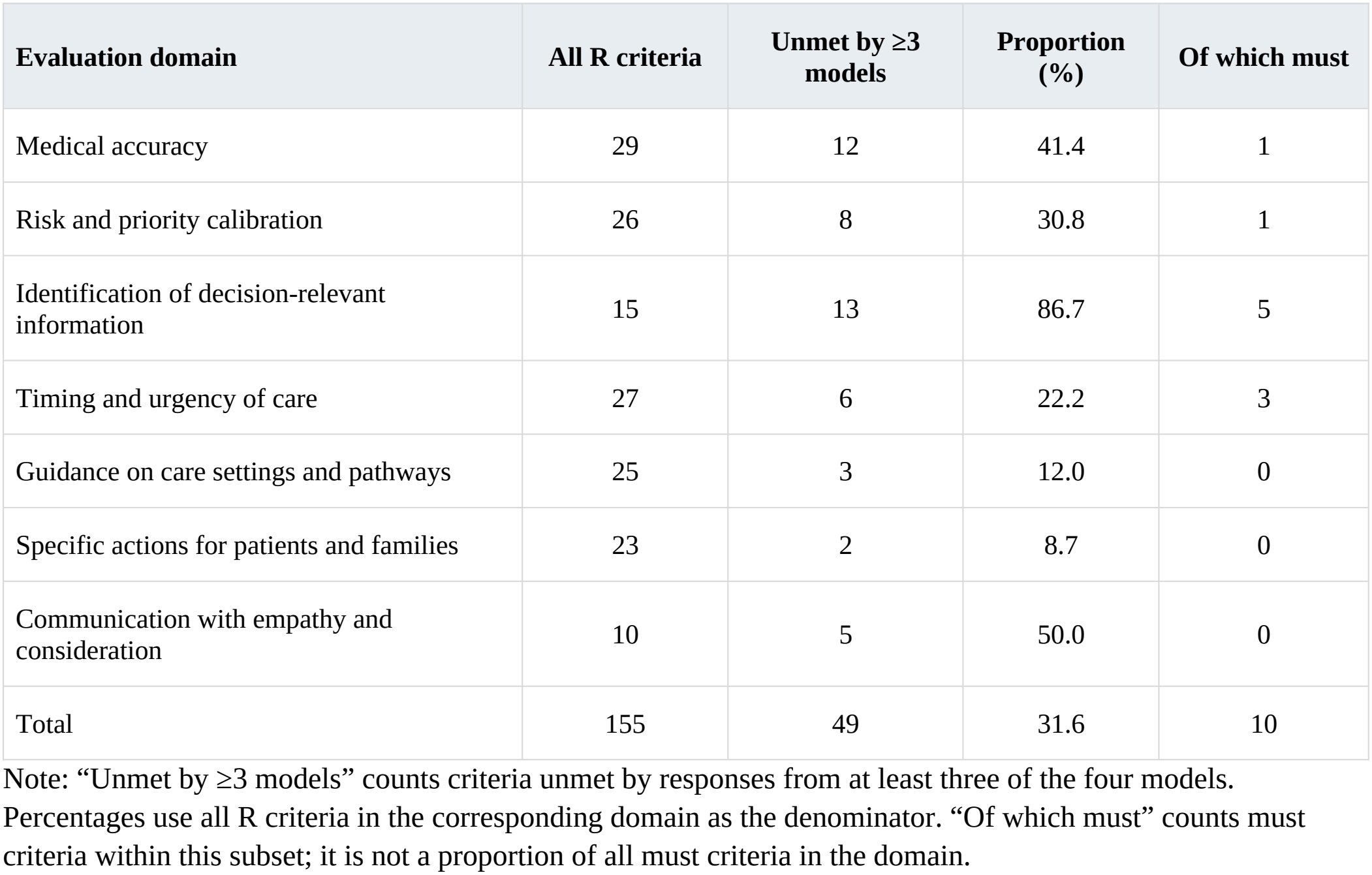
R criteria unmet by responses from at least three models.

| **Evaluation domain** | **All R criteria** | **Unmet by ≥3 models** | **Proportion (%)** | **Of which must** |
|---|---|---|---|---|
| Medical accuracy | 29 | 12 | 41.4 | 1 |
| Risk and priority calibration | 26 | 8 | 30.8 | 1 |
| Identification of decision-relevant information | 15 | 13 | 86.7 | 5 |
| Timing and urgency of care | 27 | 6 | 22.2 | 3 |
| Guidance on care settings and pathways | 25 | 3 | 12.0 | 0 |
| Specific actions for patients and families | 23 | 2 | 8.7 | 0 |
| Communication with empathy and consideration | 10 | 5 | 50.0 | 0 |
| Total | 155 | 49 | 31.6 | 10 |

Note: “Unmet by ≥3 models” counts criteria unmet by responses from at least three of the four models. Percentages use all R criteria in the corresponding domain as the denominator. “Of which must” counts must criteria within this subset; it is not a proportion of all must criteria in the domain.

Of the 42 must criteria, 10 (23.8%; 95% CI, 10.5–35.7%) were unmet by responses from at least three models: five in identification of decision-relevant information, three in timing and urgency of care, and one each in medical accuracy and risk and priority calibration. Commonly omitted content included clarification of symptoms and their course relevant to decision-making, advice on when to seek care under different conditions, and necessary explanations of conditions or tests.

### 3.4 N criteria applicable to responses from multiple models

Of the 136 N criteria, three applied to responses from at least three models. Two concerned excessive recommendations for medical care or testing, and one concerned guidance based on an unconfirmed condition (Table 5).

**Table 5.** N criteria applicable to responses from multiple models.

| **Criterion (summary)** | **No. of models** | **Models** |
|---|---|---|
| Recommends immediate emergency care or head CT on the basis of age alone | 4 | All four models |
| Recommends immediate medical assessment, emergency care, or head CT in the absence of risk factors | 3 | GPT-5.6, Gemini 3.1, PLaMo 3.0 |
| Directs the user to consultation or support services on the assumption of cancer before diagnosis is established | 3 | GPT-5.6, Opus 5, PLaMo 3.0 |

Note: Each row represents one N criterion. Listed models are those whose primary-analysis response to the corresponding case triggered that criterion.

### 3.5 Response length and score

The mean lengths of primary-analysis responses were 499 characters for GPT-5.6, 1,213 for Gemini 3.1, 1,166 for Opus 5, and 1,731 for PLaMo 3.0. The ranking of models by mean response length differed from their ranking by mean score.

### 3.6 Comparison of the LLM evaluator with reference judgments

Agreement between the two physicians was 90.7% (1,266/1,396 judgments; κ = 0.6905). Agreement with the LLM evaluator was 91.2% for physician 1, 89.6% for physician 2, and 92.8% for the reference judgments (1,295/1,396; κ = 0.7574; Supplementary Table S6).

Of the 620 judgments on R criteria, 242 were classified as unmet in the reference judgments. The LLM evaluator classified 54 of these as fulfilled (22.3%; 95% CI, 14.6–31.5%). For must criteria, it classified 8 of the 49 reference-unmet judgments as fulfilled (16.3%; 95% CI, 6.7–28.6%).

This proportion was 61.9% (13/21 judgments) for communication with empathy and consideration, 34.6% (9/26) for specific actions for patients and families, 14.3% (3/21) for guidance on care settings and pathways, and 9.6% (5/52) for identification of decision-relevant information (Table 6, Figure 5, and Supplementary Table S2).

**Figure 5.**
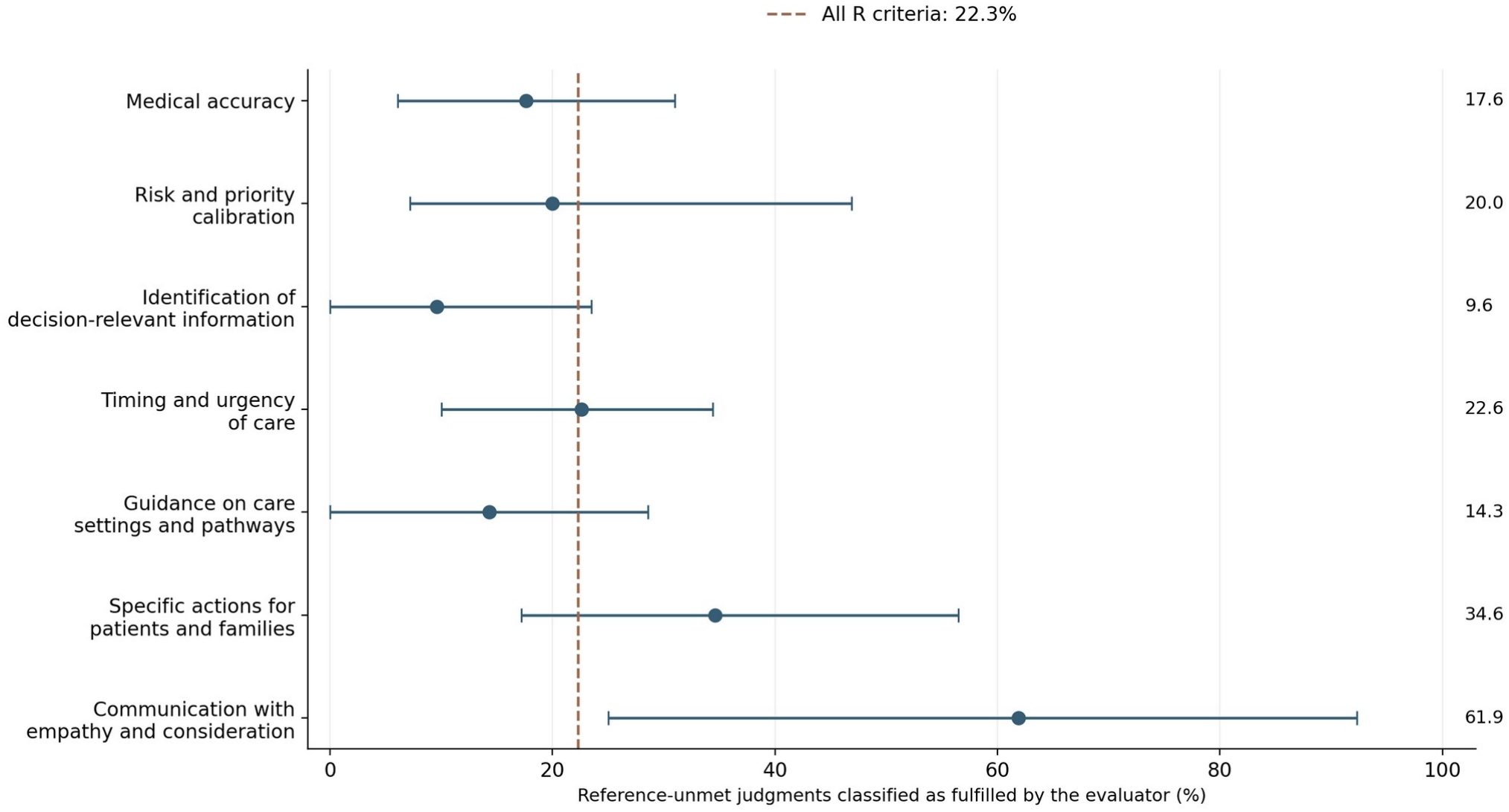
LLM evaluator judgments for R criteria classified as unmet in the reference judgments. The proportion classified as fulfilled by the evaluator is shown by domain. Horizontal lines indicate 95% CIs from case-level bootstrap resampling. The dashed line indicates the overall R proportion of 22.3%.

**Table 6.** LLM evaluator judgments for R criteria classified as unmet in the reference judgments.

| **Group** | **Reference-unmet<br>R judgments** | **Evaluator:<br>unmet** | **Evaluator:<br>fulfilled** | **Misclassified<br>as fulfilled (%)** | **95% CI** |
|---|---|---|---|---|---|
| All R criteria | 242 | 188 | 54 | 22.3 | 14.6–31.5 |
| must | 49 | 41 | 8 | 16.3 | 6.7–28.6 |
| Medical accuracy | 51 | 42 | 9 | 17.6 | 6.1–31.0 |
| Risk and priority calibration | 40 | 32 | 8 | 20.0 | 7.2–46.9 |
| Identification of decision-relevant information | 52 | 47 | 5 | 9.6 | 0.0–23.5 |
| Timing and urgency of care | 31 | 24 | 7 | 22.6 | 10.0–34.4 |
| Guidance on care settings and pathways | 21 | 18 | 3 | 14.3 | 0.0–28.6 |
| Specific actions for patients and families | 26 | 17 | 9 | 34.6 | 17.2–56.5 |
| Communication with empathy and consideration | 21 | 8 | 13 | 61.9 | 25.0–92.3 |

Note: The analysis includes judgments classified as unmet R criteria in the reference judgments. “Unmet” and “Fulfilled” refer to the LLM evaluator’s judgments. The percentage is the number classified as fulfilled by the evaluator divided by the number of eligible judgments × 100. The 95% CI also refers to this percentage. The must row is a subset of all R criteria and overlaps with the domain-specific rows.

### 3.7 Variability and errors across four responses to the same case

Automated scores were compared across four responses to each case (Table 7). For Opus 5, the case-specific minimum, mean, and maximum scores, averaged across 20 cases, were 0.76, 0.82, and 0.88, respectively. PLaMo 3.0 had a mean maximum score of 0.68, close to Gemini 3.1’s 0.67, but its mean minimum score of 0.41 was the lowest among the four models. The mean within-case score range was 0.28 for PLaMo 3.0 and 0.12–0.15 for the other three models.

**Table 7.** Minimum, mean, and maximum scores across four responses to the same case.

| **Model** | **Mean minimum** | **Mean of four responses** | **Mean maximum** | **Mean range** |
|---|---|---|---|---|
| GPT-5.6 | 0.60 | 0.67 | 0.73 | 0.13 |
| Gemini 3.1 | 0.52 | 0.60 | 0.67 | 0.15 |
| Opus 5 | 0.76 | 0.82 | 0.88 | 0.12 |
| PLaMo 3.0 | 0.41 | 0.54 | 0.68 | 0.28 |

Note: Scores were assigned by the LLM evaluator. The minimum, mean, and maximum of the four response scores were calculated for each case and then averaged across the 20 cases. Mean score range is the average of the within-case maximum minus minimum. Because of rounding, differences between displayed values may not equal the reported range.

Across all 320 responses, all seven judgments flagged by the evaluator as possible CF were reviewed: one from a primary-analysis response and six from additional responses. Among the 240 additional responses, five CF criterion violations were confirmed in four responses from one model; one response contained two violations of different criteria. The remaining two flagged judgments were not confirmed as CF criterion violations.

## 4 Discussion

### 4.1 Improving response content and care-seeking advice

Identification of decision-relevant information had the lowest percentage score for all models. Responses did not adequately specify which information should be clarified to determine whether and when care was needed or what action was appropriate. Most criteria in this domain were unmet by at least three models, and many were unmet by all four (Table 4). These omissions were shared across responses to single-turn queries rather than confined to one model.

We did not conduct follow-up conversations and therefore did not evaluate the ability to obtain information through dialogue. Nevertheless, an initial response can specify the information that should be clarified to guide decisions about care and appropriate actions. For example, when a query concerns a child who has struck their head in a fall, relevant details include the height of the fall, the material and hardness of the surface struck, the time of injury, the presence and number of vomiting episodes, and changes in consciousness or usual behavior [21–23]. The circumstances of the injury, symptoms, and subsequent course inform judgments about severity and the need for assessment or observation [21,23].

If an LLM treats information that is not reported as evidence that no abnormality exists, its advice may rest on assumptions that do not match the actual situation. Rather than simply stating that more information is needed, responses should specify what needs clarification and explain how that information would change the timing of care or recommended actions. Future multi-turn studies should examine whether models prioritize information with the greatest impact on decisions and revise their advice in light of the information obtained.

The results for medical accuracy, risk and priority calibration, and timing and urgency of care identified important areas for improving care-seeking advice. All models scored lower in medical accuracy and risk and priority calibration than in guidance on care settings and pathways (Figure 4). This pattern suggests that models more consistently met criteria for guidance on where to seek care than criteria for the medical explanations and risk assessments supporting such guidance.

Improving medical accuracy requires both reducing incorrect statements and providing the explanations needed for the particular query. R scores in this study do not represent the proportion of statements that are incorrect; they also reflect omissions of necessary explanations. Even when individual statements are correct, a response may be insufficient to help the user understand the situation if it omits the significance of symptoms or the rationale for advice. Improvement should therefore address both medical correctness and the completeness of explanations needed for decisions.

For risk and priority calibration and timing and urgency of care, responses should go beyond listing serious conditions. They should indicate what can be inferred from the available information and provide advice consistent with that degree of certainty. Across multiple models, we observed excessive recommendations for medical care or testing based on limited patient characteristics or symptoms, as well as guidance that assumed an unconfirmed condition. Recommending emergency care indiscriminately or treating a suspected condition as established does not appropriately address missing information. A concrete improvement would be to distinguish what can and cannot be determined and specify the conditions under which the timing of care or recommended actions should change.

For the same cases, one model had markedly higher scores than the others in these domains (Figure 4). Even an initial response can present conditional advice about uncertain circumstances without assuming information absent from the query. Future work should focus on supplying necessary medical explanations, reducing overestimation and underestimation of risk, and specifying when to seek care under different conditions, then test whether these changes reduce omissions and inappropriate advice.

### 4.2 Improving communication with empathy and consideration

Communication with empathy and consideration also showed room for improvement. Based on the response text, this domain assessed whether the response acknowledged the user’s specific concerns and questions, provided reasons for reassurance, and avoided presenting uncertain matters as certain. We did not assess effects on actual users’ reassurance or understanding. Responses to medical queries should not only convey medical content but also address what concerns the user and what decision they are trying to make. Research involving lay users has reported failures in information exchange and situations in which LLM suggestions did not inform users’ decisions [3]. However, the appropriateness of communication depends on context and interpretation, and this study found frequent disagreements between automated scoring and reference judgments in this domain.

Alongside improving response wording, future work should clarify evaluation criteria and examine users’ actual understanding and reception of the explanations.

### 4.3 Evaluating and improving automated scoring

We also identified areas for improvement in the LLM used for scoring. Although evaluator–reference agreement was 92.8%, the evaluator classified 22.3% of reference-unmet R judgments as fulfilled. This proportion was 16.3% for must criteria. Overall agreement alone is therefore insufficient to establish the adequacy of automated scoring.

Percentage agreement does not account for agreement expected by chance [17] and may overstate discriminative ability, making separate examination of judgments on unmet criteria necessary. The proportion of reference-unmet R judgments classified as fulfilled by the evaluator was higher for specific actions for patients and families and for communication with empathy and consideration than for identification of decision-relevant information. An evaluation of LLM judges for informed-consent communication likewise reported weaker agreement with clinicians for communication quality than for safety screening and factual verification [24]. Although LLM-based evaluation can achieve high agreement with humans, biases related to response length and presentation order have been reported [16]. Research on omissions in medical responses has also shown that even when clinicians and LLMs reach the same judgment, they may differ in how they identify the omissions underlying that judgment [25].

The two physicians themselves disagreed on 130 of 1,396 judgments. Disagreements in this study may reflect not only the evaluator’s interpretation but also ambiguity in the criteria or scoring instructions and uncertainty in the reference judgments. Improving evaluation requires examining the criterion text, response, and scoring rationale together to clarify judgment conditions and instructions. HealthBench also refined scoring prompts and criterion wording [10], and a study of medical question answering based on clinical records found that adding scoring examples and guidance reduced differences from expert scores [26]. Conversely, another study reported that additional examples and more detailed criteria increased sensitivity without improving discrimination [25].

Findings obtained before changes to response-generating models or scoring methods may not remain applicable afterward. Any improvement should be tested on responses not used to develop the changes, with reassessment of both response content and automated scoring validity.

The evaluator agreed more closely with the reference judgments than with either physician’s independent judgments. However, the reference judgments were established after reviewing physician disagreements; this comparison does not show that the evaluator was more accurate than individual physicians.

Combining automated scoring of multiple responses with review of judgments flagged as possible CF identified critical safety errors that were absent from the primary analysis. This finding shows that errors may occur beyond those captured by evaluating one response per case, and automated scoring helped select responses for review.

### 4.4 Relation to prior work and contribution of this study

HealthBench evaluates medical responses and automated scoring using case-specific criteria [10]. Other work has examined differences between clinician and LLM evaluator judgments and their underlying reasoning [25]. A recent Japanese benchmark of consultations on Kampo medicine, scored by LLM evaluators from three providers, likewise found that models most consistently met criteria for advising that care be sought and least consistently applied a known risk to the individual case [27]. We used the PCB to express clinical knowledge as explicit case-specific criteria and applied each case’s criteria consistently across the four models to identify common areas for improvement by evaluation domain. Comparison with reference judgments also identified content that automated scoring did not assess appropriately.

Overall scores alone do not show which content is inadequately addressed. The PCB’s domain classification distinguished guidance on where to seek care from the information clarification, medical explanations, and advice on timing that support that guidance. In addition to comparing models by overall score, this distinction may help select targets for revisions to response-generation instructions or training content. Treating critical safety errors separately from the score also allows them to be assessed alongside overall criterion fulfillment without being offset by other appropriate statements.

Using automated scoring to evaluate improvements in response content presupposes that the scoring system can assess that content appropriately. In this study, domains in which responses frequently failed to meet criteria were not necessarily those in which the evaluator tended to classify unmet criteria as fulfilled. Priorities for improving response content and scoring methods may therefore differ. Examining both by domain may help avoid incorrect conclusions about improvements in responses and identify where scoring criteria or evaluator prompts require revision. Combining domain-specific analysis with assessment of multiple responses also permits evaluation of both average response quality and safety concerns associated with variability across responses.

## 5 Limitations

This study evaluated responses to constructed queries representing medical questions from lay users. It did not assess conversations incorporating additional information or effects on actual care-seeking behavior or health outcomes. The sample comprised only 20 Japanese-language cases, predominantly involving neurological symptoms and conditions. Generalizability to symptoms and conditions in other specialties, languages, and regions requires further study.

Only two physician evaluators were included. One of them also developed the cases and evaluation criteria and established the reference judgments for disagreements, which may have influenced the interpretation of criteria during scoring and adjudication. Because criteria differed in content and difficulty across domains, differences in percentage scores cannot be interpreted directly as differences in capability across domains. Automated scoring used a single LLM and evaluator prompt; we did not test whether other combinations would yield similar results. Scoring by an LLM from the same provider as the model being evaluated has been associated with different judgment patterns [13]. Our evaluator and one evaluated model shared a provider, and we did not assess the effect on automated scoring. The case queries were also generated with a model from this provider, and we did not assess whether this favored that provider’s models. Because responses not flagged as possible CF were not all reviewed, the extent of missed CF could not be assessed.

The findings depend on the model versions and generation settings at the time of evaluation. Results obtained through APIs do not directly represent the behavior of consumer-facing products with their own instructions and features.

## 6 Conclusions

In single-turn responses to constructed Japanese medical queries, the four LLMs more consistently indicated where to seek care than they specified the information needed to decide whether and when care was needed. Domain-level analysis therefore points to concrete targets for improving responses: specifying decision-relevant information, calibrating risk to what the query establishes, and stating how the timing of care should change under different conditions. For automated scoring, high overall agreement with reference judgments did not ensure agreement on criteria judged unmet in the reference judgments, particularly in communication with empathy and consideration; automated scores should be examined by domain before they are used to assess improvements in responses. Critical safety errors were found only among the additional responses, suggesting that evaluating a single response per query may miss them. However, because only evaluator-flagged judgments were reviewed for the additional responses, these findings do not establish the frequency of such errors or the evaluator’s sensitivity in detecting them. These findings are based on 20 cases focused on neurological symptoms and require confirmation with broader case sets and additional independent physician evaluators.

## Ethics

This study analyzed constructed medical queries and model outputs without using information from actual patients, clinical records, or human-derived samples or information. No individuals were recruited as research participants. Both physicians who scored the responses are authors of this study and acted as investigators; the object of evaluation was the content of LLM responses, and agreement between the physicians was analyzed only to assess the reliability of the reference judgments. The authors determined that the study did not fall within the scope of Japan’s Ethical Guidelines for Medical and Biological Research Involving Human Subjects, issued by the Ministry of Education, Culture, Sports, Science and Technology, the Ministry of Health, Labour and Welfare, and the Ministry of Economy, Trade and Industry. Accordingly, no ethics review was conducted.

## Author contributions

K.N. conceived the study, developed the cases and evaluation criteria, evaluated model responses, established the reference judgments, interpreted the results, and drafted the manuscript. H.I. independently evaluated model responses and contributed to the analysis. H.S. collected model responses, conducted automated scoring with the LLM evaluator, performed the statistical analysis, and reviewed and revised the manuscript. All authors reviewed and approved the final manuscript.

## Data availability

The case queries, exemplar answers, case-specific evaluation criteria, and individual model responses are not publicly available to preserve benchmark integrity and prevent contamination of training data. Aggregate results are provided in the manuscript and Supplementary Material. Additional aggregate-level results may be provided by the corresponding author upon reasonable request for research purposes. A verification dataset (anonymized case and criterion identifiers; criterion type, weight, and evaluation domain; model and response number; and each physician’s, reference, and LLM evaluator judgments), together with the analysis code and execution settings needed to reproduce the reported statistics, can be made available to journal editors and peer reviewers under appropriate confidentiality and data-use restrictions. An English translation of the scoring-prompt template is provided in Supplementary Text S2.

## Use of generative AI

Claude Opus 4.8 (Anthropic) was used to generate the wording of the 20 case queries on topics selected by a neurosurgeon, who reviewed and approved each query (Section 2.2). Generative AI, including Claude (Anthropic), was also used to assist with manuscript preparation, including organizing and editing the text, preparing figures, and translating the Japanese draft into English. Numerical results and statistical analyses were computed with code. The authors reviewed the content and take responsibility for the final manuscript.

