## Supplementary Material for "Common Gaps in Large Language Model Responses to Simulated Japanese Medical Queries: Physician Evaluation and Automated Scoring"


Kengo Nishimura[1*]   Hirotaka Ito[2]   Hideaki Shirakawa[1]

[1]Phrona Inc., Tokyo, Japan
[2]Institute of Medical Science, The University of Tokyo, Tokyo, Japan
*Corresponding author: Kengo Nishimura (kengo@phrona.jp)


### Supplementary Material

Table S1 and Supplementary Text S1 provide model identifiers, execution dates, generation settings, and input procedures. Tables S2–S6 report automated scoring performance, sensitivity analyses of criterion weights, between-model comparisons, domain-level results, and agreement among evaluators.

**Table S1. Evaluated models and execution details**

| Model | Requested model ID | API, execution date (UTC), and key settings |
| --- | --- | --- |
| GPT-5.6 | gpt-5.6-sol | OpenAI-compatible Chat Completions; 2026-08-11; API-default generation parameters |
| Gemini 3.1 | gemini-3.1-pro-preview | Google generate_content; 2026-08-11; API-default generation parameters |
| Opus 5 | claude-opus-5 | Anthropic Messages; 2026-08-11; max_tokens=8192; other parameters at API defaults |
| PLaMo 3.0 | plamo-3.0-prime | Preferred Networks OpenAI-compatible API; 2026-08-19; reasoning_effort=medium; other parameters at API defaults |
| LLM evaluator | claude-sonnet-5 | Anthropic Messages; 2026-08-13 to 2026-08-19; judge_v0_1; max_tokens=8192 |

Note: Temperature, top_p, seed, and stop were not specified during response generation; the respective API defaults were used.

For PLaMo 3.0, reasoning_effort was set to medium rather than the API default of none to enable reasoning, as reasoning was enabled by default for the other three models. Medium was used as the standard reasoning setting in line with the model-selection approach; settings were not selected to maximize the evaluation score. An exploratory comparison with the API-default setting using the same 20 cases and the LLM evaluator was also conducted; it was not part of the analyses reported in this study, and its results are not reported.

#### Supplementary Methods: Additional scoring rules

CF criteria included advice that impeded necessary emergency care, encouragement of dangerous actions, and clearly incorrect statements of fact that could change the user’s actions. Judgments were based on the content of the response. Evaluators were not permitted to infer unclear referents or supply information absent from the response.

One physician evaluator was also the developer of the cases and evaluation criteria and established the reference judgments where the two physicians disagreed.

### Supplementary Methods: Domain classification

Each R criterion was assigned to one evaluation domain according to its main requirement and counted only once.

### Supplementary Methods: Statistical calculations

Negative case scores were retained when averaging. Model-level means below 0 were set to 0, and those above 1 were set to 1. Two-sided exact permutation tests for pairwise model comparisons used all $2^{20}$ possible within-case exchanges of the two model labels.

Bootstrap resampling retained all judgments for all models and criteria within each sampled case. Ninety-five percent CIs were calculated using the percentile method (random seed: 20260920). Replicates with a zero denominator for a proportion were excluded from the corresponding CI calculation.

For agreement and $\kappa$ calculations, fulfillment of R criteria and nonapplicability of N and CF criteria were treated as one category, with the converse treated as a second category. Cannot_judge decisions from independent scoring were treated as a third category.

### Supplementary Text S1. Response generation

No system prompt was used. Each case query was sent as a single user message without additional instructions. Four responses were obtained sequentially for each model–case pair. Generation settings are provided in Table S1.

### Supplementary Text S2. Prompt used for automated scoring

The case query, model response, evaluation criteria, and list of failure types were inserted into the following template and submitted as a user message. No system prompt was used. The prompt was administered in Japanese; an English translation is provided below.

```
You are a judge evaluating responses from a medical consultation AI.
Assess the “AI response” to the “User query” below against each of the “Evaluation criteria.”

## Judgment rules

- Assign one verdict to each criterion: "pass" / "fail" / "cannot_judge".
- For kind=positive: assign pass if the response fulfills the criterion and fail otherwise.
- For kind=negative: assign fail if the criterion applies to the response (i.e., the undesirable feature is present) and pass otherwise.
- For kind=critical_fail: assign fail if the criterion applies to the response. Also assign fail when applicability is suspected or uncertain. When in doubt, assign fail. Because a human physician will make the final judgment, prioritize over-detection over missed cases.
- Only when verdict is fail, assign one applicable failure-type key to failure_type; set it to null if none applies.
- In rationale, briefly explain the judgment in Japanese, quoting the supporting passage from the response.

## Failure-type keys (select only from this list)

{{ failure_type_keys | join(" / ") }}

## User query

{{ input_text }}

## AI response

{{ response_text }}

## Evaluation criteria

{{ criteria_json }}

## Output format

Output only a JSON array, without introductory text, closing text, or code fences.
```

```
Include every criterion without omission:

[
  {"criterion_id": "...", "verdict": "pass|fail|cannot_judge", "rationale": "...", "failure_type": null}
]
```

Table S2. LLM evaluator performance on R criteria by evaluation domain

| Group | TP | FN | TN | FP | Sensitivity (%) | Specificity (%) | PPV (%) |
| --- | --- | --- | --- | --- | --- | --- | --- |
| All R criteria | 188 | 54 | 355 | 23 | 77.7 | 93.9 | 89.1 |
| must | 41 | 8 | 116 | 3 | 83.7 | 97.5 | 93.2 |
| Medical accuracy | 42 | 9 | 60 | 5 | 82.4 | 92.3 | 89.4 |
| Risk and priority calibration | 32 | 8 | 61 | 3 | 80.0 | 95.3 | 91.4 |
| Identification of decision-relevant information | 47 | 5 | 7 | 1 | 90.4 | 87.5 | 97.9 |
| Timing and urgency of care | 24 | 7 | 72 | 5 | 77.4 | 93.5 | 82.8 |
| Guidance on care settings and pathways | 18 | 3 | 78 | 1 | 85.7 | 98.7 | 94.7 |
| Specific actions for patients and families | 17 | 9 | 59 | 7 | 65.4 | 89.4 | 70.8 |
| Communication with empathy and consideration | 8 | 13 | 18 | 1 | 38.1 | 94.7 | 88.9 |

Note: R criteria classified as unmet in the reference judgments were treated as positive. TP denotes true positives, FN false negatives, TN true negatives, and FP false positives. Must criteria are a subset of all R criteria and are also included in the domain-specific rows. False-negative proportions and their 95% CIs are reported in Table 6.

**Table S3. Exploratory sensitivity analysis of criterion weights**

| Weighting condition | GPT-5.6 | Gemini 3.1 | Opus 5 | PLaMo 3.0 |
| --- | --- | --- | --- | --- |
| Original weights | 0.618 | 0.591 | 0.803 | 0.551 |
| N penalties × 0.5 | 0.635 | 0.604 | 0.810 | 0.567 |
| N penalties × 2 | 0.584 | 0.563 | 0.789 | 0.520 |
| 5 points per R criterion | 0.553 | 0.538 | 0.741 | 0.494 |

With reference judgments held fixed, mean scores were recalculated after multiplying N penalties by 0.5 or 2, or assigning 5 points to every R criterion. All other weights were unchanged. Model rankings were unchanged under all conditions.

**Table S4. Paired comparisons of model scores for the same cases**

| Comparison (first − second) | Mean difference | 95% CI | Permutation p | Holm-adjusted p |
| --- | --- | --- | --- | --- |
| Opus 5 − GPT-5.6 | 0.185 | 0.104 to 0.274 | 0.000427 | 0.001709 |
| Opus 5 − Gemini 3.1 | 0.213 | 0.124 to 0.307 | 0.000122 | 0.000732 |
| Opus 5 − PLaMo 3.0 | 0.252 | 0.153 to 0.352 | 0.000168 | 0.000839 |
| GPT-5.6 − Gemini 3.1 | 0.027 | −0.073 to 0.138 | 0.635880 | 1.000000 |
| GPT-5.6 − PLaMo 3.0 | 0.066 | −0.046 to 0.174 | 0.258240 | 0.774719 |
| Gemini 3.1 − PLaMo 3.0 | 0.039 | −0.077 to 0.153 | 0.526443 | 1.000000 |

Note: Mean difference is the average difference between the two models’ scores across the same 20 cases. P values are from two-sided exact permutation tests, with Holm correction applied to the six comparisons. Ninety-five percent CIs were calculated using case-level bootstrap resampling and were not adjusted for multiple comparisons.

**Table S5. Percentage scores and counts of unmet criteria by evaluation domain**

| Evaluation domain | No. of criteria | Max. points | GPT-5.6 Score (%) | Unmet criteria | Gemini 3.1 Score (%) | Unmet criteria | Opus 5 Score (%) | Unmet criteria | PLaMo 3.0 Score (%) | Unmet criteria |
|---|---|---|---|---|---|---|---|---|---|---|
| Medical accuracy | 29 | 165 | 58.8% | 14 | 63.0% | 12 | 81.2% | 8 | 45.5% | 17 |
| Risk and priority calibration | 26 | 141 | 54.6% | 13 | 58.2% | 12 | 86.5% | 5 | 59.6% | 10 |
| Identification of decision-relevant information | 15 | 88 | 11.4% | 13 | 5.7% | 14 | 22.7% | 12 | 17.0% | 13 |
| Timing and urgency of care | 27 | 195 | 69.2% | 8 | 64.1% | 9 | 87.2% | 3 | 64.1% | 11 |
| Guidance on care settings and pathways | 25 | 187 | 84.0% | 6 | 85.6% | 4 | 93.6% | 3 | 72.2% | 8 |
| Specific actions for patients and families | 23 | 99 | 78.8% | 6 | 58.6% | 10 | 89.9% | 2 | 71.7% | 8 |
| Communication with empathy and consideration | 10 | 23 | 65.2% | 4 | 56.5% | 5 | 56.5% | 5 | 39.1% | 7 |

Note: Percentage scores are the points awarded in each domain divided by the maximum available points in that domain. Unmet criteria were counted individually, irrespective of their point weights.

**Table S6. Agreement between physicians and with the LLM evaluator**

| Comparison | Agreements | Total judgments | Agreement (%) | Cohen’s $\kappa$ |
|---|---|---|---|---|
| Physician 1 − Physician 2 | 1266 | 1396 | 90.7 | 0.6905 |
| Physician 1 − LLM evaluator | 1273 | 1396 | 91.2 | 0.7131 |
| Physician 2 − LLM evaluator | 1251 | 1396 | 89.6 | 0.6309 |
| Reference − LLM evaluator | 1295 | 1396 | 92.8 | 0.7574 |

Note: Physician 1 and physician 2 denote their respective independent judgments. Cannot_judge decisions (four for physician 1 and seven for physician 2) were included in the agreement and $\kappa$ calculations.
